# Preferences for chat, video and in-person contact with youth clinics among Swedish adolescents: differences by gender identity and previous use

**DOI:** 10.64898/2026.12.18.26370844

**Authors:** Lovisa Hellsten, Gunnar Brandén, Emma Sinervo, Kyriaki Kosidou, Anna M. Nielsen

## Abstract

**Background:** Youth sexual and reproductive health services increasingly offer digital contacts, but little is known about which adolescents prefer digital over in-person care. We described adolescents’ preferred mode of contact (in-person, chat or video) with Swedish youth clinics by gender identity and previous service use.

**Methods:** Cross-sectional survey, pooling three waves (2023–2024), of second-year upper secondary students (approximately 17 years) attending youth clinic outreach lectures on 115 occasions in Stockholm County, Sweden. Preferred modes of contact were described as proportions, stratified by gender identity and previous youth clinic contact, with standard errors clustered by survey occasion.

**Results:** Among 8,453 respondents, 46.3% had previously contacted a youth clinic. In-person contact was the most preferred mode in all groups (52.6%–70.2%), followed by chat (26.0%–43.4%); video was least preferred (3.8%–8.9%). Respondents without previous contact more often preferred chat than previous users (41.3% vs 17.5%) and less often preferred in-person contact (53.9% vs 78.5%). Men preferred chat more often than women (34.2% vs 26.0%), but within strata of previous contact the difference was small (2.7–3.7 percentage points), largely reflecting men’s lower previous use. Chat preference was highest among respondents with undisclosed gender identity.

**Conclusions:** In-person care was preferred across all groups. Chat was consistently preferred over video and most common among adolescents who had not yet used youth clinics, suggesting that it may lower the threshold to first contact. Research on digital care should distinguish between specific modes of contact.

**Key messages:** *What is already known on this topic:* Digital sexual and reproductive health services may improve adolescents’ access to care, but evidence on which adolescents prefer digital over in-person contact, is scarce.

*What this study adds:* Among 8,453 Swedish adolescents, in-person contact was consistently preferred in all groups and chat was consistently preferred over video; chat preference was most common among adolescents without previous youth clinic contact, and men’s higher chat preference largely reflected their lower previous use.

*How this study might affect research, practice or policy:* Research should distinguish between specific digital modes rather than treating digital care as one category. Youth centred sexual and reproductive health services may offer chat as a complement to in-person care, serving as a low-threshold entry point for groups that rarely use services.

## Introduction

Digital health services expanded rapidly during the COVID-19 pandemic,^1-3^ and hold promise for improving adolescents’ access to sexual, reproductive, and mental health services.^2-4^ Adolescents may value digital health services for confidentiality and privacy,^5^ key components of youth-friendly care that facilitate autonomous healthcare seeking.^6^

Systematic reviews of sexual and reproductive healthcare report high acceptability of remote services, including among adolescents and young adults, but point to a continued preference for in-person care where rapport and non-verbal communication matter.^7-9^ Despite this, little is known about whether groups that face barriers to engaging with youth health services, including young men,^10 11^ gender-diverse youth,^12^ and previous non-users, differ in their preferences with regard to digital versus in-person care.^1 13-15^ Much of the current research also groups telephone, video and messaging together as telehealth, obscuring possible differences in preference.^9^ Our register-based studies from Stockholm suggest that digital modes, particularly chat, may reach groups more equally than video^1^ or in-person care.^16^ However, evidence on Nordic adolescents’ preferences, particularly among youth who have not yet sought care, is scarce.

Since their establishment in the 1970s, Swedish youth clinics have offered adolescents confidential, low-threshold care encompassing sexual, reproductive, and mental health.^17 18^ Stockholm youth clinics also offer chat and video contacts. This study describes adolescents’ preferred modes of contact with youth clinics, stratified by gender identity and previous service use, using survey data collected during youth clinic outreach lectures in Stockholm.

## Methods

### Study design and participants

This cross-sectional study pooled data from three survey waves among second-year upper secondary students (approximately 17 years old) attending outreach lectures during school hours by Stockholm youth clinics in spring and autumn 2023 and autumn 2024. Each wave comprised a different student cohort. Data were collected on 115 occasions across Stockholm County and included students from vocational and academic programmes.

Students were invited to voluntarily complete an anonymous online survey via QR code at the beginning of the lecture. Attendance was not recorded and response rates could therefore not be calculated; as the survey was anonymous, repeat submissions could not be identified. Of 8,497 responses, 39 test responses and five with missing start times were excluded, leaving 8,453 for analysis (1,954 in spring 2023, 3,688 in autumn 2023, and 2,811 in autumn 2024).

### Measures

The survey (Table S1) assessed self-reported gender identity, previous youth clinic contact, and preferred mode of contact (*“If you could choose freely, what would you prefer? In person visit, video call or chat?”; one option only)*. As the focus was digital modes of contact, telephone was not included. Gender identity was categorized as woman, man, gender-diverse, or undisclosed (response option “prefer not to say”).

### Statistical analysis

Proportions and standard errors clustered by survey occasion were calculated overall and stratified by gender identity and previous service use. Gender differences were also compared within strata of previous contact. In sensitivity analyses, preferences were estimated with multinomial logistic regression adjusted for survey term and previous contact, and with linear probability models including fixed effects for survey occasion (Table S4). Given the descriptive aim and non-random sampling, no inferential testing was performed.

### Patient and public involvement

Adolescents were not involved in the design or conduct of this study. The survey was developed together with youth clinic staff, drawing on their experience of adolescents’ contact with the clinics, and was administered during youth clinic outreach lectures. Findings have been shared with Stockholm youth clinics.

### Ethics approval

Ethical approval was granted by the Swedish Ethical Review Authority (Dnr 2021-03075 and 2023-02929-02). Lecturers verbally informed students that participation was entirely voluntary, and completing the anonymous survey was considered consent to participate. Under the Swedish Ethical Review Act, persons aged 15 or older may consent themselves; parental consent was not required.

## Results

Of 8,453 respondents, 50.6% identified as women, 40.9% as men, 5.8% as gender-diverse, and 2.7% had an undisclosed gender identity. Overall, 46.3% reported previous youth clinic contact. Among respondents with previous contact, most (94%) had attended an in-person visit. Among non-users, the most common reason was no perceived need (89%), followed by unawareness of youth clinics (9%; asked in autumn 2023 and autumn 2024 only) (Table S2).

In-person contact was the most preferred mode across all gender identities, highest among women and lowest among youth with undisclosed gender identity (70.2% vs 52.6%). Chat was conversely most frequently preferred among respondents with undisclosed gender identity (43.4%), and more often preferred by men than women (34.2% vs 26.0%). Video was the least preferred mode overall, although almost twice as often preferred among gender-diverse respondents (8.9%) compared to other gender categories (3.8%–4.7%) (Figure 11).

**Figure 11.**
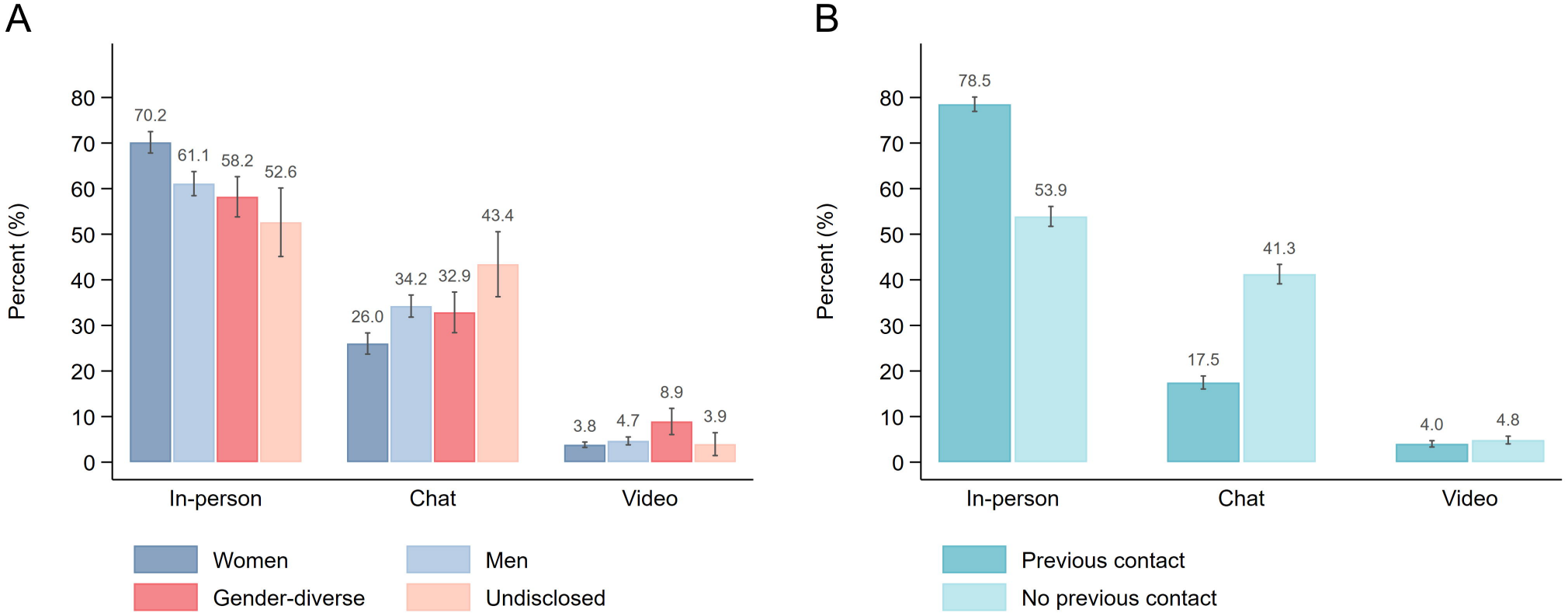
Preferred mode of contact with youth clinics stratified by gender identity and previous clinic contact. Percentage of respondents preferring in-person contact, chat, or video contact, stratified by (A) gender identity and (B) previous youth clinic contact. Error bars represent 95% confidence intervals; standard errors clustered by survey occasion. Data for panel A are presented in online supplemental table S3.

Respondents with previous contact more often preferred in-person contact than those without previous contact (78.5% vs 53.9%), whereas youth without previous contact more often preferred chat (41.3% vs 17.5%). These patterns were sustained across all gender identities. Within strata of previous contact, men and women differed little in chat preference (19.8% vs 16.1% among previous users; 41.8% vs 39.1% among non-users); the crude gender difference thus largely reflected men’s lower previous service use (Table 1).

After adjustment for survey term and previous contact, the difference between men and women in chat preference decreased from 8.2 to 2.8 percentage points (95% confidence interval (CI) 0.5–5.2), with similar estimates when accounting for survey occasion (Table S4).

**Table 1.**
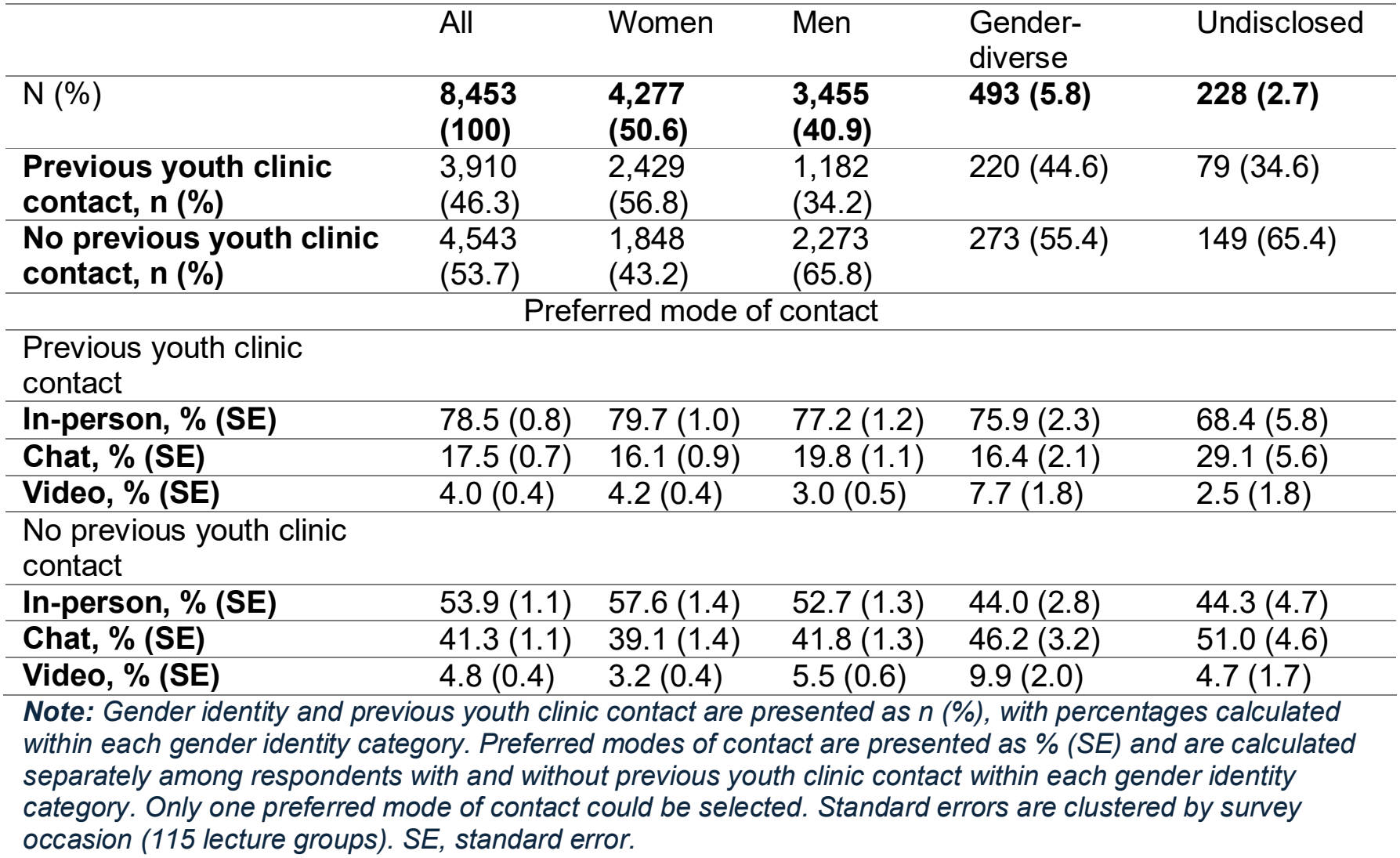
Gender identity, previous youth clinic contact, and preferred mode of contact with youth clinics according to previous service use.

|  | All | Women | Men | Gender-diverse | Undisclosed |
|---|---|---|---|---|---|
| N (%) | **8,453 (100)** | **4,277 (50.6)** | **3,455 (40.9)** | **493 (5.8)** | **228 (2.7)** |
| **Previous youth clinic contact, n (%)** | 3,910 (46.3) | 2,429 (56.8) | 1,182 (34.2) | 220 (44.6) | 79 (34.6) |
| **No previous youth clinic contact, n (%)** | 4,543 (53.7) | 1,848 (43.2) | 2,273 (65.8) | 273 (55.4) | 149 (65.4) |
| Preferred mode of contact |  |  |  |  |  |
| Previous youth clinic contact |  |  |  |  |  |
| **In-person, % (SE)** | 78.5 (0.8) | 79.7 (1.0) | 77.2 (1.2) | 75.9 (2.3) | 68.4 (5.8) |
| **Chat, % (SE)** | 17.5 (0.7) | 16.1 (0.9) | 19.8 (1.1) | 16.4 (2.1) | 29.1 (5.6) |
| **Video, % (SE)** | 4.0 (0.4) | 4.2 (0.4) | 3.0 (0.5) | 7.7 (1.8) | 2.5 (1.8) |
| No previous youth clinic contact |  |  |  |  |  |
| **In-person, % (SE)** | 53.9 (1.1) | 57.6 (1.4) | 52.7 (1.3) | 44.0 (2.8) | 44.3 (4.7) |
| **Chat, % (SE)** | 41.3 (1.1) | 39.1 (1.4) | 41.8 (1.3) | 46.2 (3.2) | 51.0 (4.6) |
| **Video, % (SE)** | 4.8 (0.4) | 3.2 (0.4) | 5.5 (0.6) | 9.9 (2.0) | 4.7 (1.7) |

***Note:*** *Gender identity and previous youth clinic contact are presented as n (%), with percentages calculated within each gender identity category. Preferred modes of contact are presented as % (SE) and are calculated separately among respondents with and without previous youth clinic contact within each gender identity category. Only one preferred mode of contact could be selected. Standard errors are clustered by survey occasion (115 lecture groups). SE, standard error.*

## Discussion

This study found that in-person care was the most preferred mode across all groups. Despite the expansion of digital services, adolescents did not seem to prefer digital over in-person care. Findings are consistent with preferences among adolescents and general patient populations,^8 15 19-21^ and with service-use patterns in our total-population studies from Stockholm.^1 16^ In line with findings among UK sexual health service users,^22^ chat was preferred over video in all groups, suggesting that digital modes of contact are not interchangeable. Broad concepts such as telemedicine or remote care may therefore obscure meaningful differences in how groups prefer and use specific digital modes of contact.

Adolescents without previous contact more often preferred chat, suggesting that chat may be an acceptable first point of contact.^18^ Asynchronous secure messaging has similarly been associated with increased youth sexual and reproductive healthcare use.^23^ The preferences reported here mirror service use in the same setting, where uptake varied less across groups for chat than video^1^ and for digital than in-person contacts.^16^ However, previous users’ preferences may also reflect familiarity with in-person visits, whereas non-users’ preferences are hypothetical.

Preferences also differed by gender identity. Men’s higher chat preference largely reflected lower previous use, consistent with lower sexual and reproductive healthcare use among young men.^1 10^ Young men have however described digital formats as a possible way to prepare for in-person care.^24^

While previous non-use was most common among men, it was also common among respondents with undisclosed gender identity, who most often preferred chat. We hypothesise that non-disclosure of gender identity may reflect broader privacy concerns that also influence service engagement, and that chat may appeal through its perceived confidentiality and accessibility, advantages previously noted in research on transgender and gender-diverse youth.^14 15^ Whereas providers report confidentiality concerns^8^ and loss of control over the meeting environment in video contacts,^18^ the comparative advantage of different digital modalities from a youth perspective nonetheless requires further investigation.

Previous research indicates that mode of contact is closely linked to the purpose of the visit, and the suitability of the mode of contact.^15 18^ The preference for in-person care, also observed elsewhere,^25^ may be explained by barriers identified in previous studies, which suggest that rapport is harder to establish remotely, and that non-verbal cues, privacy and confidentiality are harder to deliver via video contacts.^7 26 27^ The use of chat-based contacts has on the other hand been described as suitable for information, quick questions and follow-up in interviews with providers.^18^ From an integrated sexual and reproductive health and rights perspective, such low-threshold support may better match the needs of previous non-users, most of whom reported no perceived need for care (Table S2).

For practice, our findings support offering digital and in-person care as complementary rather than equivalent options. Chat contacts differ fundamentally from in-person visits in terms of care and support offered, but as part of broader services they might enable a first contact, particularly for hard-to-reach groups. In Sweden, online consultations among young adults partly replaced and partly added to in-person visits,^28^ and in England, online sexual health services attracted younger users than clinics.^29^ This suggests that digital options may extend, rather than substitute, in-person care.

### Strengths and limitations

Strengths include the large sample recruited across Stockholm County, students from both vocational and academic programmes, and differentiation between digital modes.

Limitations include the self-selected convenience sample; findings may thus not represent adolescents more broadly. Limited sociodemographic information (gender identity) was collected, and responses may have been influenced by the classroom setting, survey changes (response options added in autumn 2023), and the absence of telephone as a response option. Preferences among non-users were hypothetical, and the undisclosed gender group is likely heterogeneous. Preferences may also differ by reason for seeking care (sexual and reproductive or mental health). Finally, Swedish youth clinic services are low threshold, free of charge and confidential. In settings where in-person care is costly or restricted, young people may more often choose digital routes to overcome both financial and practical barriers.^30^ Preferences may therefore differ in other contexts, and may be most transferable to other settings with universal, free youth services.

## Conclusions

In-person care was preferred across all groups. Chat was consistently preferred over video and most common among adolescents without previous youth clinic contact, among whom men were over-represented. Offering chat alongside in-person care may lower the threshold to first contact for groups that rarely use youth clinics.

## Supporting information

Research checklist STROBE

## Data Availability

All data produced in the present study are available upon reasonable request to the authors.

## Acknowledgements

We thank Erik Gustavsson, head of the Stockholm youth clinics, for facilitating youth clinic staff coordination and data collection, as well as the students who took part in the survey and the staff from Stockholm youth clinics who carried out the outreach lectures and facilitated data collection.

## Contributors

LH and AN conceived and designed the study, and developed the survey in collaboration with staff from the youth clinics, and coordinated data collection. KK acquired funding and provided supervision to LH. ES assisted with preparing data and GB conducted the statistical analyses. LH prepared the table and figure for the manuscript, made minor updates to the statistical analyses, and drafted the manuscript. All authors critically revised, provided input, and approved the final manuscript. LH is the guarantor of the study. Claude (Anthropic) was used for minor updates of the statistical code, to cluster standard errors by survey occasion, and to adjust for survey term and survey occasion in the sensitivity analysis; the code was critically reviewed and run by LH. Claude (Anthropic) was used to help adapt the manuscript to the journal’s format.

## Ethics approval

This study involves human participants and was approved by the Swedish Ethical Review Authority (Dnr 2021-03075 and 2023-02929-02). Participants were verbally informed that participation was entirely voluntary, and completing the anonymous survey was considered consent to participate. Under the Swedish Ethical Review Act, persons aged 15 or older may consent themselves; parental consent was not required.

## Data availability statement

Data are available upon reasonable request. The data are not publicly available because of the conditions of the ethical approval; anonymised data may be made available from the corresponding author on reasonable request, in accordance with Swedish regulations. The survey questions are provided in online supplemental table S1, and analysis code is available from the corresponding author on request.

