## Supplementary material for "Preferences for chat, video and in-person contact with youth clinics among Swedish adolescents: differences by gender identity and previous use": Research checklist STROBE: Research checklist STROBE.docx

### Research checklist: STROBE statement for cross-sectional studies

Manuscript: Preferences for chat, video and in-person contact with youth clinics among Swedish adolescents: differences by gender identity and previous use. Sections refer to the manuscript file; S = online supplemental material.

| **Section/topic** | **Item** | **Recommendation** | **Reported in** |
| --- | --- | --- | --- |
| Title and abstract | 1 | (a) Indicate the study’s design with a commonly used term in the title or the abstract; (b) provide an informative and balanced summary of what was done and what was found | Abstract, Methods (“Cross-sectional survey”); Abstract |
| **Introduction** | | | |
| Background/rationale | 2 | Explain the scientific background and rationale for the investigation being reported | Introduction, paragraphs 1–2 |
| Objectives | 3 | State specific objectives, including any prespecified hypotheses | Introduction, paragraph 3 (descriptive aim; no prespecified hypotheses) |
| **Methods** | | | |
| Study design | 4 | Present key elements of study design early in the paper | Methods, Study design and participants |
| Setting | 5 | Describe the setting, locations, and relevant dates, including periods of recruitment, exposure, follow-up, and data collection | Methods, Study design and participants (Stockholm County; spring 2023, autumn 2023, autumn 2024; 115 occasions) |
| Participants | 6 | (a) Give the eligibility criteria, and the sources and methods of selection of participants | Methods, Study design and participants |
| Variables | 7 | Clearly define all outcomes, exposures, predictors, potential confounders, and effect modifiers | Methods, Measures; Table S1 |
| Data sources/measurement | 8* | For each variable of interest, give sources of data and details of methods of assessment | Methods, Measures; Table S1 (full questionnaire) |
| Bias | 9 | Describe any efforts to address potential sources of bias | Methods, Study design and participants (anonymous survey); Statistical analysis (clustering, sensitivity analyses); Discussion, Strengths and limitations |
| Study size | 10 | Explain how the study size was arrived at | Methods, Study design and participants (all responses during three waves; 8,497 responses, 8,453 analysed) |
| Quantitative variables | 11 | Explain how quantitative variables were handled in the analyses | Methods, Measures (gender identity categories) |
| Statistical methods | 12 | (a) Describe all statistical methods; (b) methods used to examine subgroups and interactions; (c) how missing data were addressed; (d) analytical methods taking account of sampling strategy; (e) sensitivity analyses | Methods, Statistical analysis (a, b, d, e); Methods, Study design and participants (c: exclusions); Table S4 |
| **Results** | | | |
| Participants | 13* | (a) Report numbers of individuals at each stage of study; (b) give reasons for non-participation at each stage; (c) consider use of a flow diagram | Methods, Study design and participants (8,497 → 8,453; reasons for exclusion; response rate not available because attendance was not recorded). No flow diagram. |
| Descriptive data | 14* | (a) Give characteristics of study participants; (b) indicate number of participants with missing data for each variable of interest | Results, paragraph 1; Table 1; Table S2 |
| Outcome data | 15* | Report numbers of outcome events or summary measures | Table 1; Figure 1; Table S3 |
| Main results | 16 | (a) Give unadjusted estimates and, if applicable, confounder-adjusted estimates and their precision (eg, 95% confidence interval); (b) report category boundaries; (c) consider translating estimates of relative risk into absolute risk | Results; Table 1 (% and SE); Figure 1 and Table S3 (95% CI); Table S4 (adjusted estimates and percentage-point differences) |
| Other analyses | 17 | Report other analyses done, eg, analyses of subgroups and interactions, and sensitivity analyses | Results, paragraph 4; Table S4 |
| **Discussion** | | | |
| Key results | 18 | Summarise key results with reference to study objectives | Discussion, paragraph 1; Conclusions |
| Limitations | 19 | Discuss limitations of the study, taking into account sources of potential bias or imprecision | Discussion, Strengths and limitations |
| Interpretation | 20 | Give a cautious overall interpretation of results considering objectives, limitations, multiplicity of analyses, results from similar studies, and other relevant evidence | Discussion, paragraphs 1–4 |
| Generalisability | 21 | Discuss the generalisability (external validity) of the study results | Discussion, Strengths and limitations |
| **Other information** | | | |
| Funding | 22 | Give the source of funding and the role of the funders | Funding statement |

*Give information separately for exposed and unexposed groups, if applicable. STROBE checklist items reproduced in abbreviated form from www.strobe-statement.org.
