## Supplementary material for "Preferences for chat, video and in-person contact with youth clinics among Swedish adolescents: differences by gender identity and previous use": Supplemental material BMJSRH.docx

### *Table S1. Youth online survey on previous youth clinic visits and preferred mode of contact.* English translation of the Swedish questionnaire.

| **Item** | **Question** | **Options** |
| --- | --- | --- |
| **1)** | Have you visited a youth clinic (in person or digitally)? | - Yes, I have visited a youth clinic - No |
| 1.1) | If yes, how did you seek help? (select all that apply) | - Visited a youth clinic - Had a video call - Wrote/chatted (”Alltid öppet”*) - Talked on the phone |
| 1.2) | If no, why not? (select up to 3 options that apply) | - No need - Inconvenient opening hours - Felt embarrassing - Too far away - Did not dare - Prefer to seek help elsewhere - Did not know about youth clinics** |
| **2)** | If you could choose freely, what would you prefer? (only 1 option) | - In-person visit to a youth clinic - Video call - Chat (e.g., chat/digital messaging) |
| **3)** | What is important to you if you contact the youth clinic? (select up to 3 options that apply) | - Confidentiality - Being able to contact the youth clinic without people close to me finding out (e.g., parents, partner, siblings) - Not missing other activities (e.g., school or training) - Flexibility (e.g., being able to take a call from home) - Drop-in slots or the ability to make an appointment at short notice - Being able to ask questions and receive answers online - Feeling welcome and comfortable (e.g., environment, staff attitude) |
| **4)***** | Have you sought help at another type of clinic — not a youth clinic — for issues related to sexual and reproductive health or mental health? | - Yes, at a primary care center - Yes, through school health services - Yes, at a psychiatric clinic - Yes, at a gynecological clinic (in-person) - Yes, through another digital healthcare provider - No |
| **5)** | I identify as (only 1 option) | - Woman - Man - Non-binary - Other - Prefer not to say |
| **N/A** | Information upon completion of survey | Your participation is valuable and helps us improve. Thank you for your response!  Do you have an anonymous question or anything else you are wondering about? Download the *Alltid Öppet* app to contact us, book an appointment, or chat with us!  You can find your nearest youth clinic through UMO.se. Here you will also find links to support and answers to many common questions.  Read more about us: <https://www.ungdomsmottagningarna.se/>  Find your nearest clinic: <https://www.umo.se/hitta-mottagning/>  Alltid Öppet (app): <https://www.1177.se/Stockholm/fragor--svar/nationellt/sa-fungerar-varden/vad-ar-appen-alltid-oppet/> |

*Alltid öppet is the eHealth platform in Region Stockholm through which reservations for time, contacts with healthcare providers and information can be sent and received. **Response option added to autumn survey 2023 and maintained in autumn 2024. ***Item 4 added in autumn survey 2023.

### Table S2. Gender identity, previous contact with youth clinics, modes of previous contact, and reasons for not seeking care.

|  | **All** | **Women** | **Men** | **Gender-diverse** | **Undisclosed** |
| --- | --- | --- | --- | --- | --- |
| Respondents by gender identity | 8,453 (100%) | 4,277 (50.6%) | 3,455 (40.9%) | 493 (5.8%) | 228 (2.7%) |
| **Yes, have had a previous youth clinic contact** | **3,910 (46.3%)** | **2,429 (56.8%)** | **1,182 (34.2%)** | **220 (44.6%)** | **79 (34.6%)** |
| *In-person visit* | 3,679 (94%) | 2,296 (95%) | 1,111 (94%) | 199 (90%) | 73 (92%) |
| *Video* | 301 (8%) | 243 (10%) | 26 (2%) | 30 (14%) | 2 (3%) |
| *Chat* | 413 (11%) | 312 (13%) | 58 (5%) | 34 (15%) | 9 (11%) |
| *Telephone* | 1,707 (44%) | 1,120 (46%) | 458 (39%) | 94 (43%) | 35 (44%) |
| **No, have not had previous youth clinic contact** | **4,543 (53.7%)** | **1,848 (43.2%)** | **2,273 (65.8%)** | **273 (55.4%)** | **149 (65.4%)** |
| *No need* | 4,033 (89%) | 1,624 (88%) | 2,074 (91%) | 220 (81%) | 115 (77%) |
| *Opening hours* | 101 (2%) | 48 (3%) | 38 (2%) | 14 (5%) | 1 (1%) |
| *Embarrassed* | 150 (3%) | 57 (3%) | 65 (3%) | 22 (8%) | 6 (4%) |
| *Distance* | 64 (1%) | 16 (1%) | 31 (1%) | 11 (4%) | 6 (4%) |
| *Afraid* | 222 (5%) | 106 (6%) | 70 (3%) | 34 (12%) | 12 (8%) |
| *Contacted other clinic* | 210 (5%) | 96 (5%) | 79 (3%) | 28 (10%) | 7 (5%) |
| *Unaware of youth clinics*† | 305 (9%) | 96 (7%) | 167 (9%) | 21 (10%) | 21 (18%) |

**Note:** Data are presented as n (%). Percentages for previous youth clinic contact are calculated within each gender category. Percentages for the modes of contact are calculated among respondents reporting previous youth clinic contact, and are not mutually exclusive. Therefore, percentages within the gender categories do not sum to 100%. Percentages for the reasons for no previous contact are similarly calculated among respondents reporting no previous youth clinic contact, and respondents could report up to three reasons. Therefore, percentages within the gender categories do not sum to 100% for these answers either.

† *“Unaware of youth clinics” was not included as a response option in the spring 2023 survey; percentages were therefore calculated among respondents surveyed in autumn 2023 and autumn 2024.*

### Table S3. Preferred mode of contact with youth clinics by gender identity (data underlying Figure 1A).

|  | **All** | **Women** | **Men** | **Gender-diverse** | **Undisclosed** |
| --- | --- | --- | --- | --- | --- |
| n | 8,453 | 4,277 | 3,455 | 493 | 228 |
| In-person, % (95% CI) | 65.3 (63.2–67.4) | 70.2 (67.8–72.5) | 61.1 (58.5–63.7) | 58.2 (53.8–62.6) | 52.6 (45.1–60.1) |
| Chat, % (95% CI) | 30.2 (28.2–32.3) | 26.0 (23.7–28.3) | 34.2 (31.8–36.7) | 32.9 (28.4–37.3) | 43.4 (36.3–50.5) |
| Video, % (95% CI) | 4.5 (3.9–5.0) | 3.8 (3.2–4.4) | 4.7 (3.8–5.5) | 8.9 (6.0–11.8) | 3.9 (1.4–6.5) |

**Note:** Percentages with 95% confidence intervals based on standard errors clustered by survey occasion (115 lecture groups), among all respondents in each gender identity category, not stratified by previous youth clinic contact. Only one preferred mode of contact could be selected.

**Table S4. Sensitivity analyses: preferred mode of contact by gender identity and previous youth clinic contact, crude and adjusted for survey term, previous contact and survey occasion.**

|  | **Percentage, % (95% CI)** | | **Difference, percentage points (95% CI)** | | |
| --- | --- | --- | --- | --- | --- |
|  | **Crude** | **Adjusted*** | **Crude** | **Adjusted*** | **Survey-occasion fixed effects†** |
| **Prefer in-person contact** | | | | | |
| Women | 70.2 (67.8–72.5) | 67.7 (65.8–69.5) | Ref. | Ref. | Ref. |
| Men | 61.1 (58.5–63.7) | 64.1 (62.1–66.1) | −9.1 (−11.8 to −6.3) | −3.5 (−5.9 to −1.1) | −2.6 (−5.0 to −0.2) |
| Gender-diverse | 58.2 (53.9–62.6) | 58.6 (54.8–62.3) | −12.0 (−16.5 to −7.4) | −9.1 (−13.1 to −5.1) | −8.1 (−12.0 to −4.3) |
| Undisclosed | 52.6 (45.3–60.0) | 55.8 (48.4–63.3) | −17.5 (−25.1 to −9.9) | −11.8 (−19.6 to −4.1) | −11.6 (−19.8 to −3.4) |
| No previous contact | 53.9 (51.7–56.1) | 54.4 (52.4–56.3) | Ref. | Ref. | Ref. |
| Previous contact | 78.5 (77.0–80.1) | 78.1 (76.7–79.6) | 24.6 (22.6 to 26.6) | 23.8 (21.8 to 25.7) | 22.6 (20.6 to 24.5) |
| **Prefer chat** | | | | | |
| Women | 26.0 (23.7–28.3) | 28.5 (26.6–30.3) | Ref. | Ref. | Ref. |
| Men | 34.2 (31.8–36.6) | 31.3 (29.6–33.0) | 8.2 (5.6 to 10.9) | 2.8 (0.5 to 5.2) | 2.2 (−0.2 to 4.5) |
| Gender-diverse | 32.9 (28.5–37.3) | 32.6 (28.8–36.3) | 6.8 (2.2 to 11.5) | 4.1 (0.0 to 8.2) | 3.6 (−0.6 to 7.8) |
| Undisclosed | 43.4 (36.4–50.4) | 40.2 (33.3–47.1) | 17.4 (10.4 to 24.4) | 11.8 (4.6 to 19.0) | 11.8 (4.3 to 19.3) |
| No previous contact | 41.3 (39.1–43.4) | 40.8 (39.0–42.7) | Ref. | Ref. | Ref. |
| Previous contact | 17.5 (16.1–18.9) | 17.8 (16.5–19.1) | −23.8 (−25.8 to −21.8) | −23.1 (−25.1 to −21.1) | −21.9 (−23.8 to −19.9) |
| **Prefer video** | | | | | |
| Women | 3.8 (3.2–4.4) | 3.9 (3.3–4.5) | Ref. | Ref. | Ref. |
| Men | 4.7 (3.8–5.5) | 4.6 (3.8–5.4) | 0.8 (−0.1 to 1.8) | 0.7 (−0.2 to 1.6) | 0.5 (−0.4 to 1.3) |
| Gender-diverse | 8.9 (6.1–11.8) | 8.9 (6.1–11.7) | 5.1 (2.3 to 7.9) | 5.0 (2.2 to 7.8) | 4.6 (1.8 to 7.3) |
| Undisclosed | 3.9 (1.5–6.4) | 3.9 (1.5–6.4) | 0.1 (−2.4 to 2.6) | 0.1 (−2.4 to 2.5) | −0.2 (−2.7 to 2.2) |
| No previous contact | 4.8 (4.0–5.7) | 4.8 (4.0–5.6) | Ref. | Ref. | Ref. |
| Previous contact | 4.0 (3.3–4.7) | 4.1 (3.4–4.8) | −0.8 (−1.9 to 0.2) | −0.7 (−1.7 to 0.3) | −0.7 (−1.8 to 0.3) |

**Note:** Percentages are average adjusted predictions from multinomial logistic regression; crude point estimates equal the observed percentages in Table S3 and Figure 1. Differences are in percentage points compared with the reference category (women for gender identity; no previous contact for previous youth clinic contact). *Gender identity rows adjusted for survey term and previous youth clinic contact; previous contact rows adjusted for survey term and gender identity. Adjustment for survey term alone changed no estimate by more than 0.1 percentage points. †Linear probability models with fixed effects for each survey occasion (lecture group), including gender identity and previous contact. All 95% CIs are based on standard errors clustered by survey occasion (115 lecture groups). Intraclass correlation by survey occasion was 0.03 for chat and 0.06 for video preference.
